# Heart-Brain Phase-Amplitude Coupling in Major Depression and Its Association with TMS Response

**DOI:** 10.64898/2026.12.25.26371474

**Authors:** Masataka Wada, Seigo Ninomiya, Diego Candia-Rivera, Cammie E. Rolle, Barbora Provaznikova, Corey J. Keller, John Coetzee, Sebastian Olbrich, Martijn Arns

**Author notes:** Corresponding author: Masataka Wada, M.D., Ph.D., Department of Psychiatry and Behavioral Sciences, Stanford University, Palo Alto, USA 401 Quarry Rd, Palo Alto, CA 94304.

## Abstract

Response to repetitive transcranial magnetic stimulation (rTMS) varies substantially among patients with major depressive disorder (MDD), underscoring the need for mechanistically informed biomarkers. We investigated whether phase-amplitude coupling (PAC) between cardiac and cortical rhythms is altered in MDD and predicts rTMS response. Instantaneous heart rate-electroencephalography PAC was characterized in 160 healthy participants (92 female, 68 male) and 204 patients with MDD (114 female, 90 male) from the TDBRAIN+ archive. Treatment-response analyses were conducted in 158 patients receiving left high-frequency, right low-frequency, or bilateral rTMS (82 female, 77 male). Electrodes, prediction directions, and thresholds derived from this discovery cohort were evaluated before outcome unblinding in an independent cohort of 30 patients receiving left-sided intermittent theta burst stimulation (19 female, 11 male). Patients with MDD showed greater delta-, theta-, and gamma-band PAC than healthy participants. A separate Granger causality analysis showed preferential heart-to-gamma-band EEG-power predictive directionality within the MDD group. Lower gamma-PAC at F7 predicted response across rTMS protocols, whereas theta-PAC at Fp2 showed protocol-dependent associations, with lower values associated with response to left high-frequency stimulation and higher values with response to right low-frequency stimulation. Discovery-cohort discrimination was modest (gamma AUC=0.59; theta AUC=0.67), but responder enrichment was observed (nPPV=116%) and remained comparable out-of-sample (nPPV=117-125%). Frequency-specific heart-brain coupling is altered in MDD and predicts rTMS response across independent cohorts. These findings identify cardiac-cortical PAC as a mechanistically grounded candidate biomarker for treatment stratification, while emphasizing the need for prospective studies to establish individual-level clinical utility.

## Introduction

Major depressive disorder (MDD) is a prevalent mental health condition that affects hundreds of millions of individuals worldwide and is a leading cause of disability. Approximately one-third of patients with MDD do not respond to standard antidepressant treatment. These individuals are classified as having treatment-resistant depression (TRD). Repetitive transcranial magnetic stimulation (rTMS) is one of the treatment options for TRD. However, its efficacy remains highly variable and difficult to predict at the individual level [1, 2]; [3]. This variability limits personalized care and underscores the pressing need for reliable, reproducible biomarkers to guide therapeutic decisions [4].

A growing body of evidence indicates that MDD is accompanied by autonomic imbalance and an increased risk of cardiovascular disease, reflecting a tight connection between emotional regulation and autonomic function in the cardiovascular system [5, 6] mediated by the frontal-vagal pathway. These relationships suggest that peripheral autonomic signals may offer accessible biomarkers for assessing affective dysfunction and its potential responsiveness to neuromodulation. Consistent with this framework, altered brain-heart interactions have been reported across depressive states using EEG-ECG, MEG, and functional MRI approaches, although the direction and anatomical expression of these alterations vary across methodologies [7–10]. Recent evidence indicates that low-frequency cardiac rhythms modulate alpha-band activity in the left insula, with enhanced heart-brain coupling correlating with greater depressive severity [9]. In contrast, resting-state EEG studies using nonlinear modeling have shown attenuated heart-to-brain interactions in the delta and theta bands among patients with major depressive disorder [11]. Together, these studies indicate that brain-heart interactions are altered in depression, but do not support a uniform increase or decrease in coupling across frequency bands, anatomical regions, directions of influence, and analytical measures. Beyond cardiac signals, stronger stomach-brain coupling is associated with higher levels of depression, anxiety, stress, and fatigue, suggesting that visceral-cortical synchrony across organ systems may serve as a dimensional marker of affective states [12]. However, recent work using optimized cardiac and respiratory interoception tasks found little evidence that behavioral interoceptive performance is associated with mental health symptoms, suggesting that physiological brain-body coupling may capture partly distinct processes [13]. Furthermore, recent studies have begun to elucidate the directional and region-specific characteristics of the heart-brain interaction, mediated largely via the vagus nerve [14]. Through this pathway, cardiac afferents can modulate cortical excitability and large-scale brain network dynamics, while top-down prefrontal control regulates autonomic output via the central autonomic network (CAN) [15]. A key cortical hub in this exchange is the dorsolateral prefrontal cortex (DLPFC), which integrates visceral input alongside emotional and cognitive processes and is functionally connected to the prefrontal, cingulate, and insular regions within the central autonomic network [5, 16].

Clinical neuromodulation evidence converges on this same circuit logic. Vagus nerve stimulation (VNS), an established treatment for refractory depression, engages brainstem, limbic, and prefrontal areas via vagal afferents and yields antidepressant benefits, supporting the mechanistic plausibility of targeting vagal-cortical circuits [17]. In parallel, rTMS targeting the DLPFC induces changes in heart rate, suggesting heart-brain coupling may reflect target-engagement of MDD relevant therapeutic circuitry [16]. This phenomenon is often termed TMS-induced heart-brain coupling and interpreted as engagement of central-autonomic circuitry by TMS [18]. Prior neurocardiac-guided TMS studies have primarily quantified acute TMS-evoked heart-rate changes or stimulation-locked cardiac entrainment as markers of frontal-vagal target engagement, site selection, and frontal thresholding [16, 18]. Although preliminary work has suggested that TMS-induced cardiac responses may also relate to subsequent clinical improvement [19], it remains unclear whether endogenous pretreatment cardiac-cortical coupling carries protocol-dependent prognostic information. These parallel findings situate VNS and rTMS within a shared therapeutic axis, centered on frontal-vagal connectivity, and suggest a common pathway for modulating mood and autonomic state. This mechanistic continuity across treatments motivates the use of heart-brain synchrony metrics as practical biomarkers of circuit-level engagement.

Capturing the effects of cardiac-cortical interplay presents a novel biomarker opportunity. One framework for quantifying this synchrony is phase-amplitude coupling (PAC), which is a form of cross-frequency coupling in which the phase of a slower oscillation modulates the amplitude of a faster cortical oscillation [20]. From a clinical perspective, cardiac-cortical PAC may offer a compelling, mechanistically grounded biomarker. Unlike conventional HRV or EEG measures, IHR-EEG PAC directly quantifies the temporal relationship between cardiac fluctuations and cortical oscillatory activity. This may provide complementary information about heart-brain interactions relevant to treatment response. Recent work demonstrates robust cardiac-cortical PAC across all major EEG frequency bands with large effect sizes and suggests directional influences of cardiac rhythms on cortical oscillations with implications for mental health [21]. This is particularly appealing because PAC is grounded in well-established neurophysiology, and can be measured noninvasively. Although altered cardiac-cortical coupling has previously been reported in MDD, whether baseline instantaneous heart rate (IHR)-EEG PAC predicts subsequent rTMS response has not, to our knowledge, been investigated. If particular PAC features are associated with treatment response, they could guide protocol selection and inform individualized neuromodulation strategies [22].

In this study we investigate whether baseline heart-brain PAC can serve as a biomarker for rTMS response in MDD. To be clinically useful, however, such markers must meet contemporary standards for robustness, reproducibility, and out-of-sample validation in adequately powered studies [4]. Therefore, using a large, well-characterized dataset of healthy controls (HC) and patients with MDD, we aimed to: (i) map spatial and frequency-specific PAC in both HC and MDD patients; (ii) determine whether these PAC patterns predict treatment response across different rTMS protocols; and (iii) validate findings using a blinded out-of-sample validation in an independent cohort.

## Methods and Materials

### Participants for Discovery Cohort

Data were obtained from the extended Two Decades-Brainclinics Research Archive for Insights in Neurophysiology (TDBRAIN+), comprising data collected at the Research Institute Brainclinics in Nijmegen, the Netherlands. The discovery sample included 160 healthy controls and 204 participants with a primary diagnosis of nonpsychotic major depressive disorder or dysthymia. The MDD sample comprised 45 unmedicated participants and 159 patients who received rTMS during routine clinical care. Detailed eligibility criteria and preassessment restrictions are provided in the Supplementary Methods. The contributing studies were approved by the relevant ethics committees (CMO no. 2002-008 and IRBN2008009), conducted in accordance with the Declaration of Helsinki, and included written informed consent.

Of the 159 patients who received rTMS, one discontinued treatment, and treatment response data were unavailable. Among the remaining 158 patients, 48 received left dorsolateral prefrontal cortex 10-Hz rTMS, 80 received right dorsolateral prefrontal cortex 1-Hz rTMS, and 30 received sequential bilateral stimulation rTMS. All 158 patients were included in the overall treatment-response analyses, whereas patients receiving bilateral rTMS were excluded from analyses comparing HF and LF protocols, leaving 128 patients for protocol-specific analyses. Patients received an average of 21 treatment sessions. Depression severity was assessed using the Beck Depression Inventory-II every fifth session. Detailed stimulation, targeting, and treatment-duration parameters are provided in the Supplementary Methods.

### 2.1.2. Participants for Out-Of-Sample Cohort

The independent out-of-sample cohort included 30 patients with treatment-resistant depression (19 female; mean age, 44.8 years) selected from a cohort of 46 patients recruited at the University Hospital of Psychiatry Zurich between 2018 and 2024. The remaining 16 patients were excluded due to insufficient EEG data quality. Treatment resistance was defined by persistent symptoms despite adequate treatment with at least two antidepressant classes and augmentation therapy. Detailed eligibility and medication criteria are provided in the Supplementary Methods.

All participants received left dorsolateral prefrontal cortex intermittent theta-burst stimulation consisting of 600 pulses per session for 19-21 sessions. Depression severity was assessed at baseline and end of treatment using the Hamilton Depression Rating Scale, which was converted to Montgomery-Åsberg Depression Rating Scale scores using established equivalency methods [23, 24]. Response was defined as a ≥50% reduction in Montgomery-Åsberg Depression Rating Scale scores. All participants provided written informed consent for anonymized research use, and the study was approved by the relevant Swiss ethics committee (BASEC no. Req-2024-00668). Key clinical, treatment, and electroencephalography-acquisition characteristics of the discovery and external cohorts are summarized in Supplementary Table 2.

### EEG recording and preprocessing

Discovery-cohort EEG was recorded for 6 minutes during an oddball task using a 26-channel Neuroscan NuAmps or ANT Neuro Waveguard system at 500 Hz. Data were notch-filtered at 50 Hz, band-pass filtered at 0.5-100 Hz, corrected for ocular artifacts, and processed using a previously published automated artifact-detection and channel-repair pipeline [25]. ECG was recorded from Erb’s point. In the external cohort, 2-6 minutes of eyes-closed resting-state EEG were recorded using a 22-channel Neurofax 1200 system at 1000 Hz and processed using the same pipeline. In both cohorts, EEG and ECG recordings were obtained before the initiation of rTMS treatment.

### Heart rate recording and preprocessing

Heart rate was computed using a custom pipeline that processed ECG signals to extract R-peaks and calculate RR intervals. The ECG signal was band-pass filtered between 4 and 49Hz to eliminate baseline drift and muscle artifacts. R-peaks were identified using the find_peaks function from the SciPy package. All ECG recordings were manually inspected, and datasets containing excessive noise were excluded from further analysis. RR intervals were converted to IHR (bpm) and resampled onto a uniform time grid using cubic spline interpolation. The detailed method for Heart rate recording and preprocessing is described in the supplementary materials.

## Data analysis

### Phase amplitude coupling

To quantify PAC between the IHR signal and EEG data, the IHR signal was band-pass filtered between 0.15 and 0.40Hz to extract its high-frequency phase, while the EEG data were band-pass filtered into five standard frequency bands: delta (1-4Hz), theta (4-8Hz), alpha (8-13Hz), beta (13-30Hz), and gamma (30-50Hz) to extract amplitude envelopes. The Hilbert transform was applied to the EEG and IHR time series to obtain the EEG amplitude envelope and instantaneous IHR phase, respectively. For each EEG band, instantaneous amplitude samples were assigned to 18 equal-width IHR phase bins spanning −π to π. The resulting phase-amplitude histogram was normalized to a probability distribution and compared with the uniform distribution (1/18) to compute the Tort modulation index, which was taken as a measure of PAC [20]. PAC values were calculated for each electrode and subsequently log-transformed to approximate a normal distribution.

### Granger causality

Granger causality (GC) analysis was conducted to assess directed connectivity between time-varying EEG power series and the IHR within specific frequency bands. Granger causality analysis was performed as a complementary exploratory analysis and was not used to select PAC features for treatment-response prediction. The detailed method for GC analysis is described in the supplementary materials.

### Statistics

Group differences in PAC values between HC and MDD patients were assessed using analysis of covariance (ANCOVA), with age included as a covariate. Electrodes showing the highest PAC values, averaged across subjects within each group and frequency band, were selected. FDR correction was applied across the five frequency bands, but no additional correction was applied across electrodes. When peak electrodes differed between groups, ANCOVA was conducted at both electrodes, and a band was considered significant only when both analyses showed effects in the same direction. A frequency band was considered to show a meaningful group difference only if both analyses yielded significant effects in the same direction. Within each group and for each frequency band, directional GC values (heart-to-brain vs. brain-to-heart) were compared using two-tailed paired t-tests. A total of 10 comparisons (5 frequency bands × 2 groups) were conducted, and the resulting p-values were adjusted for multiple comparisons using the FDR method. These analyses were performed using only the discovery cohort.

Primary outcome for the clinical outcomes in the discovery cohort was response as defined by a 50% decrease in BDI-II score from pre- to post-treatment. The PAC values between IHR and EEG from the discovery cohort were further examined as potential biomarkers for predicting response to TMS treatment in patients with MDD. To assess the main association between treatment response and PAC, a one-way ANCOVA was conducted for each PAC feature, with PAC as the dependent variable, response status as the between-subject factor, and age as a covariate. To examine whether this association differed according to rTMS protocol, a factorial two-way ANCOVA was conducted, including response status, rTMS protocol, their interaction, and age as a covariate. Bilateral rTMS cases were excluded from the interaction analysis. When a significant interaction was observed, follow-up analyses were conducted separately for each stimulation protocol.

ROC analyses were performed for PAC features showing either a significant overall response effect or a significant protocol-specific subgroup effect following a response-by-protocol interaction. Based on the Youden’s J statistic, an optimal cutoff was identified to classify treatment response. Using this cutoff, clinical performance metrics including positive predictive value (PPV) were calculated. Additionally, we calculated a normalized positive predictive value (nPPV), defined as the PPV divided by the overall response rate. This index represents the degree to which the predictive performance exceeds the baseline expectation derived from the overall response rate. Cohen’s d was computed from model-based estimated marginal means using the emmeans package, standardized by the model’s residual standard deviation.

Finally, the out-of-sample replication cohort was used as a blinded out-of-sample validation to confirm the results obtained from the discovery cohort using the a priori-defined primary outcome of that study (MADRS). The same analysis that showed significant predictive performance in the discovery cohort and the same cutoffs were prospectively applied to the out-of-sample replication cohort. Discovery-cohort analyses were treated as hypothesis-generating and were used to identify candidate PAC features. These candidates were subsequently evaluated in an independent cohort using electrodes, prediction directions, and thresholds fixed before outcome unblinding. Accordingly, unadjusted p-values from the discovery cohort were not interpreted as confirmatory evidence.

## Results

### Demographic data

A total of 160 HC participants and 204 participants with MDD were included in the analyses. The mean age of the HC group was 37.60 ± 16.30, while the mean age of the MDD group was 43.95 ± 12.67. There was a statistically significant difference in age between the two groups (t=-4.19, p<0.001). The HC group included 92 females, and the MDD group included 114 females. There was no significant difference in sex distribution between the two groups (χ²=1.00, p=0.31). The replication sample consisted of 19 females and 11 males (mean age 44.77; ± 12.07).

### Phase amplitude coupling between heart rate and brain oscillations

In order to examine the relationship between IHR and each EEG frequency activity, we measured PAC values for each electrode and visualized them as topoplots (Figure 1). The highest PAC values for the HC group were observed at Fp2 in the delta and theta band, P4 in the alpha band, C4 in the beta band, and F7 in the gamma band. In the MDD group, the highest PAC values were observed at Fp1 in the delta band, Fp2 in the theta band, CP4 in the alpha band, C4 in the beta band, and F7 in the gamma band. PAC values for MDD patients were significantly higher in Delta, Theta, and Gamma bands relative to HC (Delta: p<0.001; Theta: p<0.001; Gamma: p=0.0497, Table 1).

**Figure 1:**
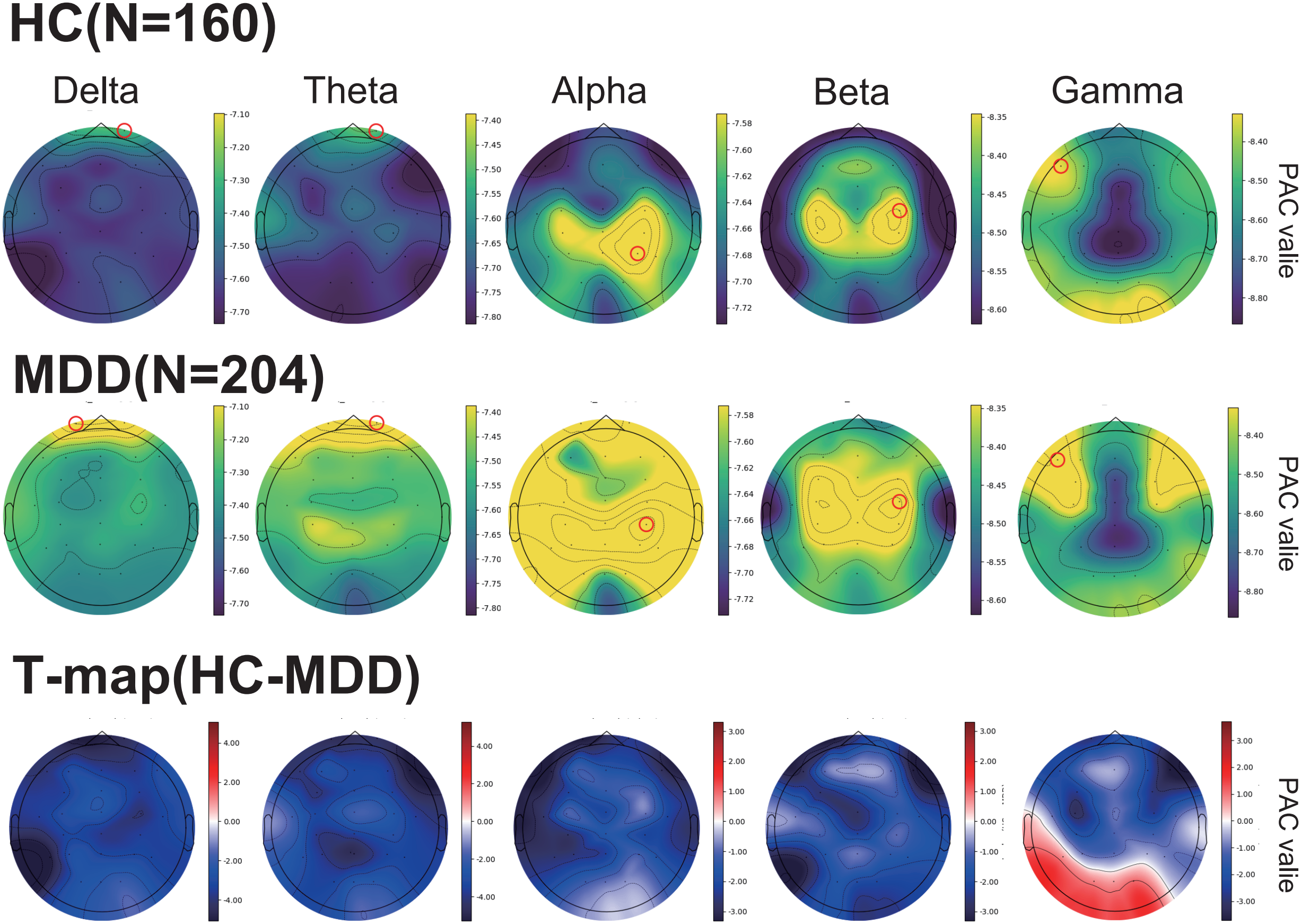
Stronger Heart-Brain Phase-amplitude coupling in MDD vs controls. This figure visualizes the topography of PAC for each frequency band for HC group (top) and MDD group (bottom), with lighter colors indicating stronger PAC. Note the high degree of similarity in PAC topography between HC and MDD groups, with maximum PAC at the frontal pole for slower frequency bands (theta and delta) and sensorimotor strip topography for alpha and beta bands and dorsolateral prefrontal topography for the gamma frequency.

**Table 1.**
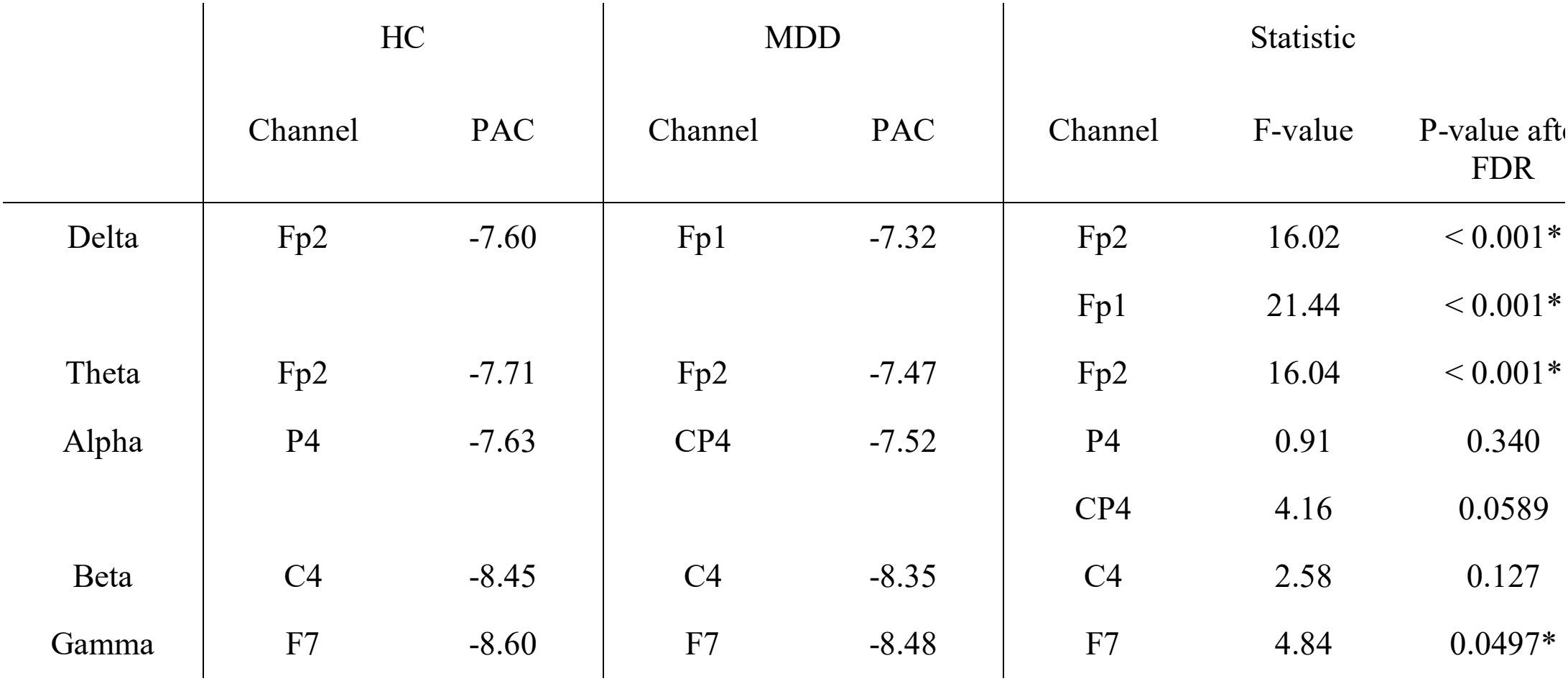
Phase-amplitude coupling between electroencephalography signals and instantaneous heart rate within specific frequency bands.

|  | HC |  | MDD |  | Statistic |  |  |
|  | Channel | PAC | Channel | PAC | Channel | F-value | P-value afte[illegible] FDR |
|---|---|---|---|---|---|---|---|
| Delta | Fp2 | -7.60 | Fp1 | -7.32 | Fp2 | 16.02 | < 0.001* |
|  |  |  |  |  | Fp1 | 21.44 | < 0.001* |
| Theta | Fp2 | -7.71 | Fp2 | -7.47 | Fp2 | 16.04 | < 0.001* |
| Alpha | P4 | -7.63 | CP4 | -7.52 | P4 | 0.91 | 0.340 |
|  |  |  |  |  | CP4 | 4.16 | 0.0589 |
| Beta | C4 | -8.45 | C4 | -8.35 | C4 | 2.58 | 0.127 |
| Gamma | F7 | -8.60 | F7 | -8.48 | F7 | 4.84 | 0.0497* |

We also performed a subgroup analysis of MDD participants, separating the unmedicated sample (n = 45) from the medicated sample (n = 158; supplementary Figure 1). The overall topographic pattern remained consistent across both cohorts. However, PAC values were stronger in unmedicated participants compared to medicated participants. However, PAC values were stronger in unmedicated than medicated participants, such that the elevated PAC observed relative to healthy controls was more pronounced in the unmedicated subgroup.

### Granger causality between IHR and brain oscillations

To assess Granger-predictive directionality between IHR and brain oscillations, we performed GC analysis. Only gamma-band activity in MDD showed preferential Granger-predictive directionality from heart to brain (Gamma; t=3.00, p=0.030, Supplementary Table 1).

### TMS Treatment prediction analyses using discovery cohort

A one-way ANCOVA across all TMS protocols revealed a significant main effect of Gamma-PAC at F7 (F=5.40, p=0.021, Cohen’s d=0.42, Figure 2A) with no significant interaction between TMS protocol (HF-rTMS vs. LF-rTMS) and response (F=0.009, p=0.92). In contrast, a factorial two-way ANCOVA showed no significant main effect of response on Theta-PAC at Fp2 (F=0.225, p=0.636, Cohen’s d=0.037), but revealed a significant response-by-protocol interaction (F=5.678, p=0.0187; Table 2). Given this interaction, subgroup analyses were conducted separately for each TMS protocol. The HF-rTMS group showed a significant responder-non-responder difference in Theta-PAC (F=4.456, p=0.0404, Cohen’s d=0.532), whereas the LF-rTMS group did not (F=2.342, p=0.130, Cohen’s d=0.368).

**Figure 2.**
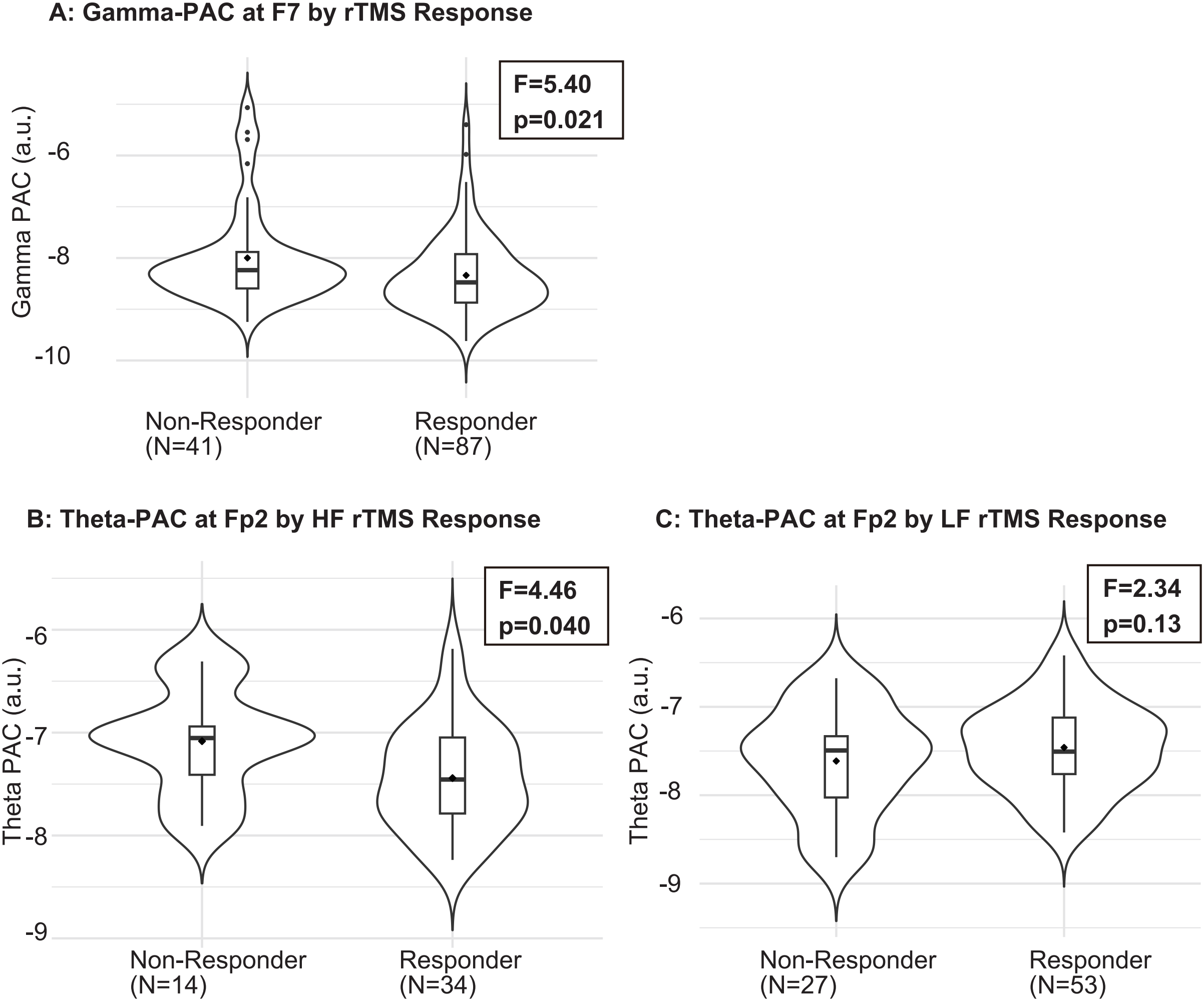
TMS Protocol specific differences in Heart-Brain Phase Amplitude Coupling in Responders vs. Non-Responders. This figure depicts phase-amplitude coupling (PAC) values in responders and non-responders. The top panel shows Gamma-PAC at F7, reflecting response across the overall repetitive transcranial magnetic stimulation (rTMS) protocol. A one-way ANCOVA across all TMS protocols revealed a significant main effect of Gamma-PAC at F7 (F=5.40, p=0.021). The bottom panels illustrate Theta-PAC at Fp2: the bottom-left panel reflects response during left HF rTMS, while the bottom-right panel reflects response during right LF rTMS. The HF-rTMS group showed a significant effect on Theta-PAC (F=4.46, p=0.040), while the LF-rTMS group did not show a significant effect on Theta-PAC (F=2.34, p=0.13), but numerically in the opposite direction.

**Table 2:**
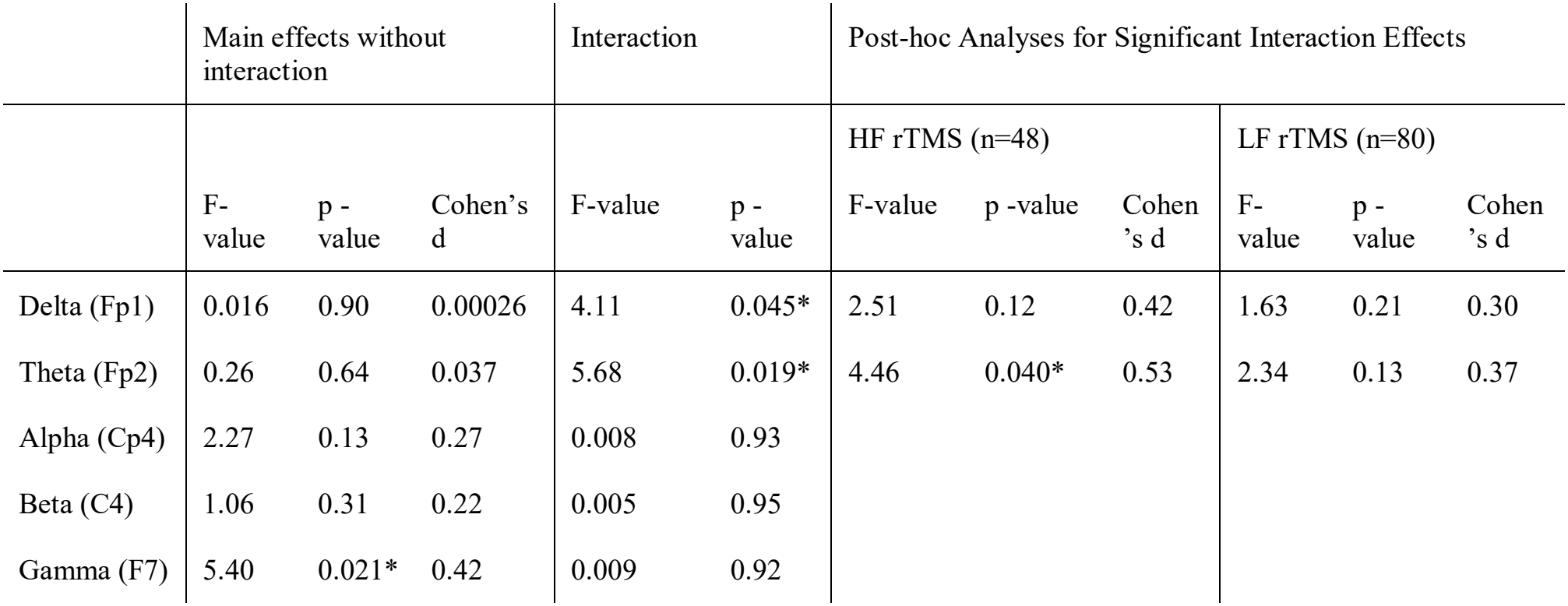
Association Between Baseline PAC and Subsequent Treatment Response Across Frequency Bands and Post-hoc analysis. Overall treatment-response analyses included 158 patients, while response-by-protocol interaction and protocol-specific subgroup analyses included 128 patients (HF, n=48; LF, n=80).

ROC analysis was performed to assess the ability of Gamma-PAC to predict TMS response. The AUC was 0.59 for predicting response and the optimal cutoff was -8.39 with a PPV of 70.3% (nPPV=115.7%, Figure 3A).

**Figure 3.**
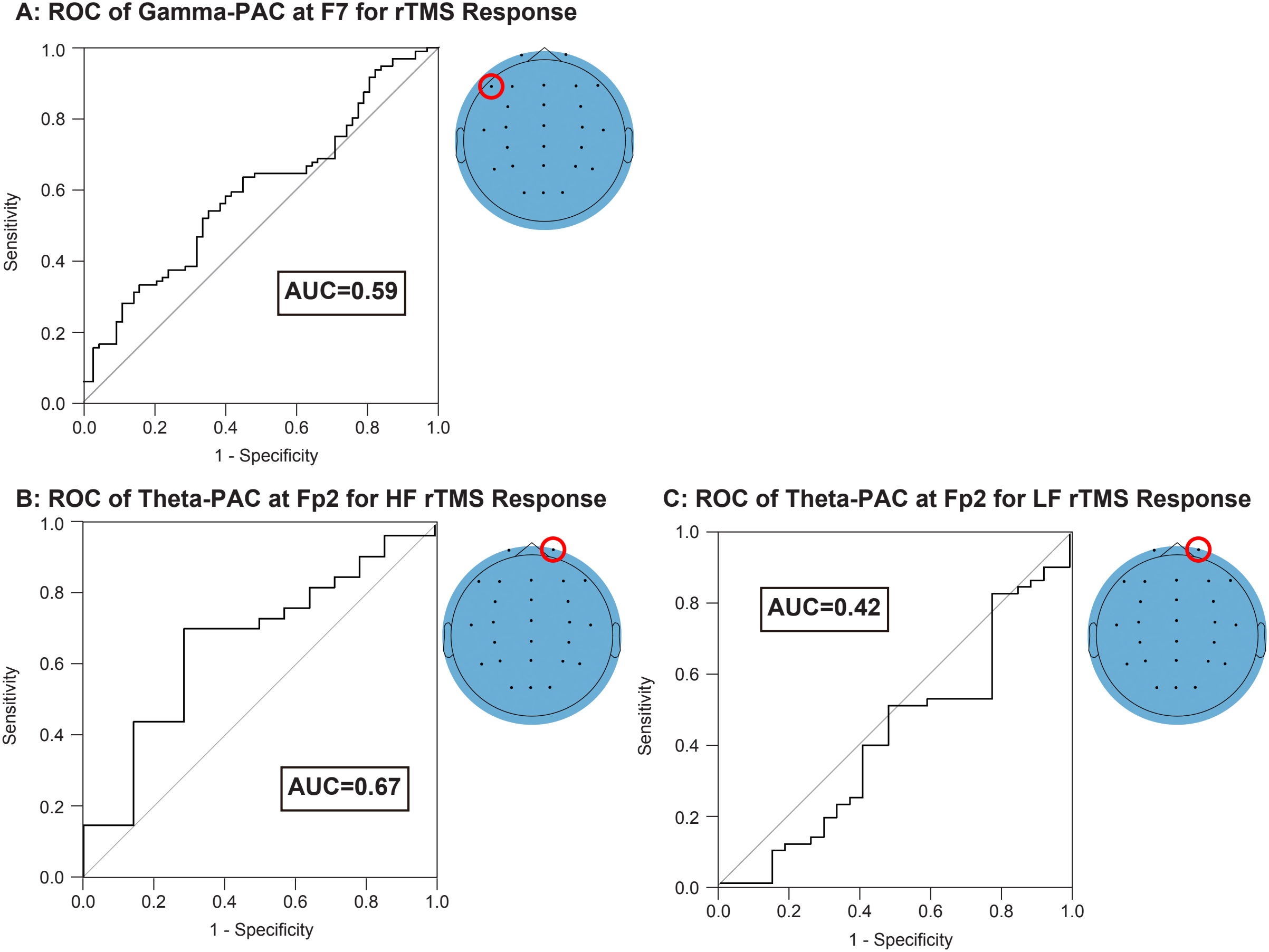
ROC Curves for Predicting rTMS Response Using Phase Amplitude Coupling. This figure illustrates the receiver operating characteristic (ROC) curve for predicting repetitive transcranial magnetic stimulation (rTMS) therapy response using phase amplitude coupling (PAC). The top panel shows Gamma-PAC at F7, reflecting response independent of rTMS protocol. The bottom panels illustrate Theta-PAC at Fp2: the bottom-left panel reflects response during left HF rTMS, while the bottom-right panel reflects response during right LF rTMS with prediction in opposite directions.

ROC analysis was performed to assess the ability of Theta-PAC to predict response separately for each TMS protocol. For the HF protocol, the AUC was 0.67, and the optimal cutoff was -7.14. For the LF protocol, the AUC was 0.42, with an optimal threshold of -7.03. Applying the HF-derived threshold to the combined cohort (low-PAC=HF TMS; high-PAC=LF TMS) produced an overall accuracy of 53.9%, with a PPV of 79.2% (nPPV=116.5%, Figure 3B).

### TMS Treatment prediction analyses in out-of-sample replication cohort

Based on the analysis using the discovery cohort, Gamma-PAC at F7 and Theta-PAC at Fp2 predicted treatment response and respective cutoff values were applied prospectively to the out-of-sample replication cohort, blinded to outcomes. Results were unblinded after having been shared with authors BP and SO and performance was verified. Prediction for both Gamma-PAC and Theta-PAC were replicated in the expected direction with nPPV values quite similar to the discovery sample (Gamma, PPV: 42.9%, nPPV: 116.9%, Theta, PPV: 45.8%, nPPV: 125.0%).

## Discussion

In this study, we demonstrated robust PAC between IHR and EEG signals in both HC and patients with MDD, with significantly stronger PAC in the delta, theta, and gamma frequency band for the MDD group. In a separate Granger causality analysis, IHR showed greater predictive influence on gamma-band EEG power than the reverse direction within the MDD group. Furthermore, while Gamma-PAC indicated whether a subject was likely to respond to any rTMS protocol, Theta-PAC showed protocol-dependent associations with response across left-sided HF and right-sided LF rTMS in the discovery cohort. Strengths of this study include the use of a well-characterized, large dataset assembled over two decades (TDBRAIN+), and automated preprocessing pipelines, and validation of predictive findings in a blinded out-of-sample replication cohort.

Gamma- and Theta-PAC may provide complementary forms of prognostic information. Importantly, baseline PAC was evaluated as a candidate marker of subsequent treatment response, rather than as a marker of treatment-induced physiological changes. By contrast, Theta-PAC showed protocol-dependent predictive utility: lower Theta-PAC was associated with response for left-sided HF-TMS, whereas higher Theta-PAC was linked to response following right-sided LF-TMS. The directionally consistent findings in a blinded out-of-sample cohort provide preliminary support for the reproducibility of these associations, indicating that Gamma-PAC was associated with treatment response across rTMS protocols, whereas Theta-PAC showed protocol-dependent associations in the discovery cohort, suggesting potential relevance for future studies of treatment selection (Figure 4).

**Figure 4:**
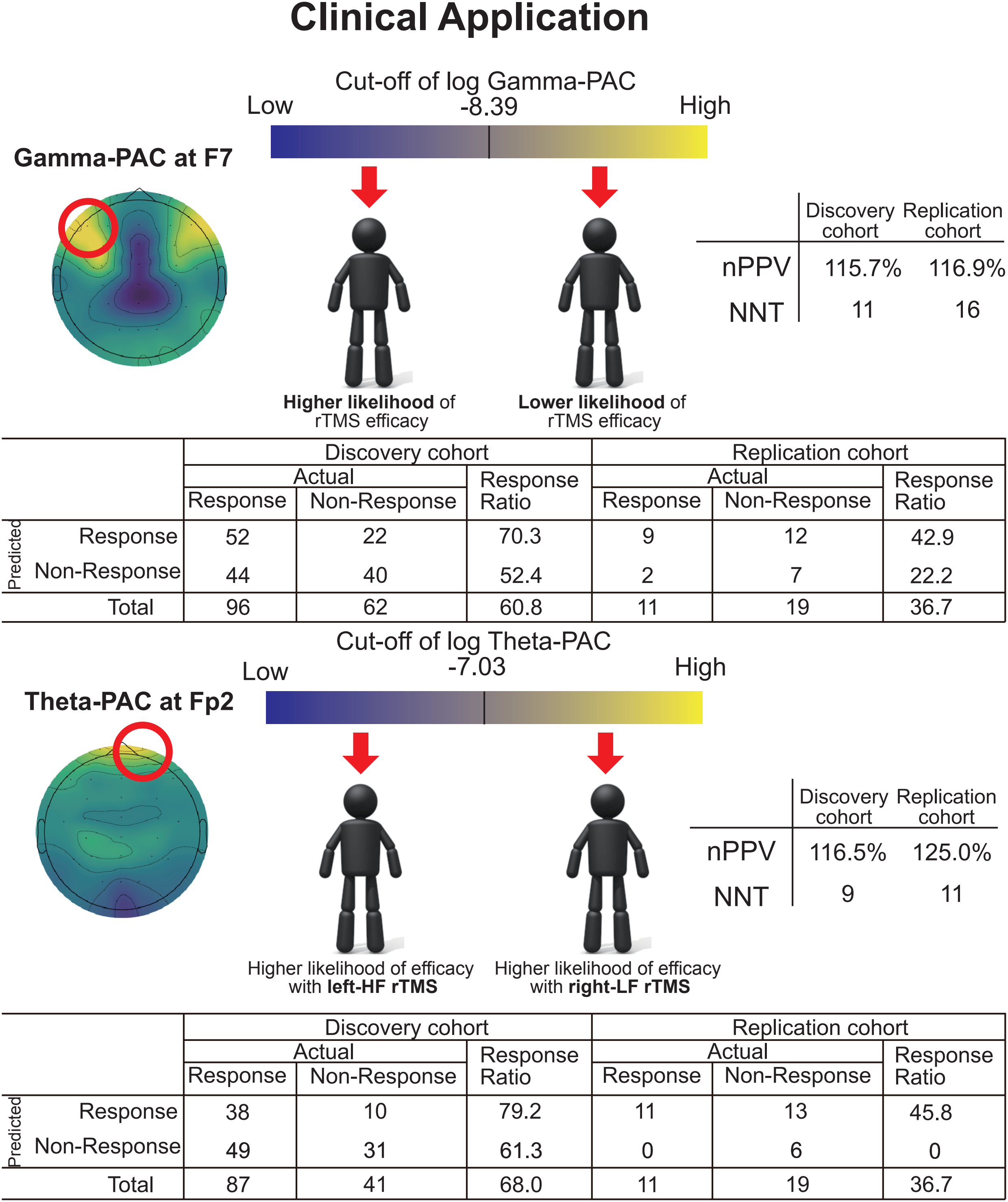
Graphical summary of results and exploratory associations between PAC and rTMS treatment response. This figure summarizes the predictive utility of PAC for rTMS treatment response. The top panel shows that Gamma-PAC predicts overall rTMS responsiveness, while the bottom panel illustrates the exploratory protocol-dependent associations between Theta-PAC and treatment response. Lower Theta-PAC was associated with response to left-sided HF-rTMS, whereas higher Theta-PAC showed a nonsignificant trend toward response to right-sided LF-rTMS. The HF-derived cutoff of -7.14 was applied to the discovery and external cohorts for response classification. The external cohort received only left-sided iTBS and therefore did not validate PAC-guided selection between HF- and LF-rTMS.

Although the overall discriminative performance and classification accuracy of PAC were modest, PAC-based stratification identified subgroups with higher response rates than the overall cohort. These findings therefore suggest preliminary responder enrichment rather than reliable individual-level prediction. This apparent discrepancy is expected because AUC summarizes average ranking performance across all thresholds, whereas nPPV captures threshold-specific utility relative to the cohort’s baseline response rate. In the out-of-sample cohort, the observed responder enrichment (nPPV=125%) was directionally consistent with the discovery findings, despite modest overall discrimination. Importantly, these findings were obtained using pre-specified electrodes and thresholds carried forward from the discovery cohort, reinforcing the robustness and practical value of this selective application.

IHR-EEG coupling may predict rTMS response by reflecting the functional integrity of the central autonomic network, which integrates visceral signals and modulates cortical excitability. Vagally mediated heart-rate variability is associated with frontal midline theta activity, a marker of top-down regulation of emotion and physiology [26, 27]. Higher Theta-PAC at Fp2 among responders to right-sided LF stimulation may therefore indicate a frontopolar network particularly responsive to this protocol. Gamma-PAC at F7 may instead reflect DLPFC excitability and plasticity, as prefrontal gamma oscillations have been linked to long-term potentiation and TMS-induced aftereffects [28]. In our cohort, weaker Gamma-PAC predicted response across HF and LF protocols, suggesting greater capacity for DLPFC reorganization. Together, Theta- and Gamma-PAC may index complementary aspects of prefrontal network function relevant to rTMS response.

In addition to its association with rTMS response, elevated IHR-EEG PAC in the delta, theta, and gamma bands provides further evidence that cardiac-cortical interactions are altered in MDD. This finding broadly converges with previous EEG, MEG, and functional MRI studies demonstrating abnormal brain-heart interactions across depressive states [7, 9–11, 29]. However, the direction of these abnormalities has not been uniform. Previous studies have reported intensified cortical control of cardiac dynamics in subclinical depression [7], increased modulation of left-insular alpha activity by low-frequency cardiac rhythms in MDD [9], and altered brain-autonomic coupling within insular and cingulate regions [10]. By contrast, nonlinear EEG-ECG analyses have identified attenuated heart-to-brain interactions in the delta and theta bands [11]. These apparently divergent results likely reflect differences in frequency band, anatomical region, direction of interaction, cardiac measure, and analytical framework. Accordingly, our observation of increased IHR-phase-to-EEG-amplitude coupling does not necessarily conflict with studies using nonlinear causality, heartbeat-related neural responses, or HRV-driven fMRI. A separate Granger causality analysis suggested preferential predictive directionality from IHR to gamma-band EEG power within the MDD group. Most importantly, whereas previous studies have primarily characterized cross-sectional abnormalities, the present results extend this literature by suggesting that baseline cardiac–cortical coupling may also carry prognostic information for rTMS response. Several limitations should be acknowledged. First, the retrospective discovery dataset combined studies collected over more than two decades. Although this heterogeneity may enhance ecological validity by including diverse participants and recording contexts, it also introduces uncontrolled variability that may limit interpretability. The external cohort was relatively small and single-site, further constraining generalizability. Second, unmeasured physiological and behavioral factors may have influenced PAC. Because respiration was not recorded, respiratory sinus arrhythmia and respiration-related cortical modulation could not be separated from specifically cardiac influences. Medication status, anxiety or arousal, and residual motion were also not fully modeled. Third, EEG acquisition differed between cohorts, with task-based oddball recordings in the discovery cohort and resting-state recordings in the external cohort. Thus, despite directionally consistent findings, the external analysis does not constitute a complete replication under harmonized conditions. Fourth, data-driven identification of peak-PAC channels in the discovery dataset may have introduced residual circularity, although channel selection was performed without treatment-outcome labels and electrodes were prespecified for external evaluation. Future studies should use predefined regions of interest, harmonized electrode definitions, or nested cross-validation. Fifth, the effect sizes and overall discriminative performance were modest, and the external cohort was small. The findings should therefore be considered preliminary evidence for candidate biomarkers rather than validation of a clinically actionable tool for individual treatment selection. Finally, the proposed role of Theta-PAC in selecting between left- and right-sided TMS remains preliminary because the external cohort received only left-sided stimulation and therefore did not directly test protocol selection. Larger prospective, multisite studies using standardized acquisition and balanced stimulation protocols are needed to establish generalizability and clinical utility.

In summary, we report stronger heart-brain PAC in MDD across the delta, theta, and gamma bands, supporting brain-body hypercoupling as a potential marker of depression. Gamma- and Theta-PAC predicted overall and protocol-dependent rTMS response, respectively, and showed directionally consistent performance in a blinded out-of-sample cohort. These findings support further evaluation of PAC as a candidate biomarker for rTMS stratification.

## Data Availability

Discovery-cohort EEG data and the associated preprocessing code are publicly available through the TDBRAIN repository. Analysis code used to generate the reported results is available from the corresponding author on reasonable request. Individual-level data from the external cohort are not publicly available because the participant consent and institutional data-sharing agreements do not permit unrestricted repository deposition. Access to derived data may be considered upon reasonable request, subject to institutional approval and applicable data-use agreements.

## Acknowledgements

We would like to acknowledge the invaluable guidance and support of Dr. Nolan Williams, who passed away during the course of this work. His insights and mentorship were instrumental in shaping this study.

## CRediT Author Statement

Masataka Wada: Conceptualization, Methodology, Software, Formal Analysis, Visualization, Project Administration, Writing - Original Draft, Writing - Review & Editing.

Seigo Ninomiya: Methodology, Formal Analysis, Writing - Review & Editing.

Diego Candia-Rivera: Methodology, Writing - Review & Editing.

Cammie E. Rolle: Methodology, Writing - Review & Editing.

Barbora Provaznikova: Investigation, Resources, Data Curation, Writing - Review & Editing.

Corey J. Keller: Methodology, Writing - Review & Editing.

John Coetzee: Methodology, Writing - Review & Editing.

Sebastian Olbrich: Investigation, Resources, Data Curation, Writing - Review & Editing.

Martijn Arns: Conceptualization, Investigation, Resources, Data Curation, Supervision, Writing - Review & Editing.

## Use of Artificial Intelligence

AI was used to assist with formatting and presentation of author-developed code and to refine, edit, and format text originally written by the authors for clarity and readability. The authors reviewed and verified all AI-assisted outputs and take full responsibility for the content of the manuscript.

