## Supplementary Methods for "Heart-Brain Phase-Amplitude Coupling in Major Depression and Its Association with TMS Response"

**Appendix**

**Supplementary Method 1. Discovery-cohort eligibility criteria**

Participants with MDD were required to have a primary diagnosis of nonpsychotic MDD or dysthymia and a baseline Beck Depression Inventory-II score greater than 14 or Hamilton Depression Rating Scale score greater than 16 (1,2). Exclusion criteria included previous electroconvulsive therapy, epilepsy, traumatic brain injury, a current psychotic disorder, cardiac pacemaker implantation, metallic implants in the head, and pregnancy. Healthy controls were excluded if they had a personal or family history of mental illness, brain injury, neurological disorder, serious medical illness, or substance or alcohol addiction, or if they had a first-degree relative with bipolar disorder, schizophrenia, or a genetic disorder. Participants were instructed to refrain from caffeine and smoking for at least 2 hours and from alcohol for at least 6 hours before assessment.

**Supplementary Method 2. Discovery-cohort rTMS treatment**

rTMS was administered using either a Magstim Rapid2 stimulator (Magstim Company, Spring Gardens, United Kingdom) or a Deymed DuoMag XT-100 stimulator with a 70-mm figure-of-eight coil. For the high-frequency protocol, 10-Hz rTMS was delivered over the left dorsolateral prefrontal cortex at 110%-120% of resting motor threshold in 30 trains of 5 seconds, separated by 30-second intertrain intervals, for a total of 1500 pulses per session.

For the low-frequency protocol, 1-Hz rTMS was delivered continuously over the right dorsolateral prefrontal cortex at 110%-120% of resting motor threshold for a total of 1200 pulses per session. In the sequential bilateral protocol, right-sided low-frequency stimulation was administered first at 1000 pulses per session, followed by the full left-sided high-frequency protocol. The dorsolateral prefrontal cortex was localized using either the 5-cm rule or the Beam F3/F4 method.

Beck Depression Inventory-II scores were obtained every fifth session for clinical monitoring. Treatment continued until participants achieved response or remission, or until improvement reached a plateau across two consecutive assessments, corresponding to five treatment sessions. Participants received an average of 21 sessions.

**Supplementary Method 3. External-cohort eligibility and treatment**

The external cohort was drawn from 46 patients with treatment-resistant depression recruited at the University Hospital of Psychiatry Zurich between 2018 and 2024. Treatment resistance was defined as persistent depressive symptoms despite adequate trials of at least two antidepressant classes and augmentation therapy administered at adequate dosages and durations.

Eligible participants were adults experiencing moderate-to-severe depressive episodes who continued psychotherapy and remained on stable medication regimens throughout treatment. One participant was not receiving antidepressant medication for clinical reasons. Patients with substance abuse, newly developed acute suicidality, or recent medication changes or discontinuation were excluded because these factors could confound treatment outcomes.

All participants received left dorsolateral prefrontal cortex intermittent theta-burst stimulation consisting of 600 pulses per session across 19-21 sessions.

**Supplementary Method 4: EEG recording and preprocessing**

All 6-min EEG recordings were acquired using the same hardware platform, either a Neuroscan NuAmps amplifier with Quickcap (Compumedics, Australia) or an ANT Neuro Waveguard Cap, at a sampling rate of 500Hz. A high cutoff filter at 100Hz was applied prior to digitization. EEG signals were recorded with the ground placed at Fpz. Preprocessing was performed using a previously published pipeline implemented in Python, as described in detail by van Dijk et al. (2022) (3). Data were notch-filtered at 50 Hz, and band-pass filtered (0.5-100 Hz). Electrooculography (EOG) was recorded using electrodes placed 3 mm above the left eyebrow, 1.5 cm below the left lower eyelid, and 1.5 cm lateral to the outer canthi of each eye. Bipolar vertical/horizontal EOG were derived from the raw EOG pairs and ocular artifacts were removed by linear regression applied channel-wise (4). Artifacts were automatically detected, if a channel exhibited artifacts in more than 66% of the recording, it was repaired using a Euclidean distance-weighted average of at least three neighboring channels. Datasets in which more than 66% of segments contained artifacts were excluded from further analysis. Additional artifacts (muscle activity, step/jump shifts, high kurtosis, and extreme voltage swings) were detected using band-limited envelopes and robust statistics, with short padding, and contaminated samples were masked. Independent component analysis (ICA) was not performed, as the 26-channel montage does not offer sufficient spatial sampling to yield reliable or physiologically interpretable independent components (5). Electrocardiography (ECG) was measured from Erb's point. EEG was recorded during an oddball task for 6 minutes.

EEG data for the out-of-sample replication cohort were collected clinically at the University Hospital of Psychiatry Zurich using a 22-channel montage and a Neurofax 1200 amplifier (Nihon Kohden), with electrode impedances held below 5 Ω. Resting-state, eyes-closed EEGs of 2 to 6 minutes duration were acquired from each subject, at a sampling rate of 1000 Hz. All EEG data were fully anonymized and provided in raw form to the independent analysis team for preprocessing and evaluation. Preprocessing was performed in the same way as in the Discovery cohort.

**Supplementary Method 5: Granger causality analysis**

GC analysis was conducted to assess directed connectivity between EEG signals and IHR within specific frequency bands (6). EEG data were extracted from the electrode showing the strongest PAC value for each diagnostic group and frequency band. Time-frequency analysis was performed to examine the spectral power of EEG signals across multiple frequency bands. The EEG data were segmented into 2-second windows with 50% overlap. Spectrograms were computed using the short-time Fourier transform with a Hanning window, and power spectral density was estimated. Spectral power in each band was obtained by averaging power within each respective frequency range. IHR data were filtered in the same way as in the PAC analysis and then resampled to 1Hz to align with the EEG power time series. Prior to analysis, each time series was standardized (z-scored) to have a mean of zero and a standard deviation of one, ensuring comparability across different scales. A vector autoregressive (VAR) model was then fitted to the standardized data to analyze dynamic interdependencies between the two time series (Equation 1) (7). The optimal lag order 𝑝 was determined based on the Akaike Information Criterion (AIC), with a maximum lag of 3 (Equation 2) (8).

Yt = A1Yt-1 + A2Yt-2 + ・・・+ ApYt-p + ut	(1)

Where Yt contains the two time series, namely IHR and band-limited EEG power at time 𝑡, Ai are coefficient matrices for lag 𝑖, p is the lag order, and ut is the residual vector at time 𝑡.

AIC(p) = lnu(p) + 8pT	(2)

Where, u(p) is the residual covariance matrix for the VAR model with lag order 𝑝, and T is the effective sample size. The unrestricted VAR model was fitted using the lag order selected by the Akaike Information Criterion. The restricted model was constructed by setting the predictor time series to zero while retaining the original response time series and the same lag order. Granger causality was calculated as the natural logarithm of the ratio of the residual variance of the response variable in the restricted model to that in the unrestricted model. The Granger causality value was calculated as the natural logarithm of the ratio of residual variances between the restricted and unrestricted models (Equation 3).

(3) GC=ln(σr^2/σu^2)

where σr^2 is the residual variance from the restricted model and σu^2 is from the unrestricted model. This analysis was conducted in the IHR-to-EEG-power and EEG-power-to-IHR directions, yielding GC values for each direction of influence.

**Supplementary Table 1.** Granger causality between electroencephalography signals and instantaneous heart rate within specific frequency bands

|  | HC | | | MDD | | |
| --- | --- | --- | --- | --- | --- | --- |
|  | direction | t-value | p -value after FDR | direction | t-value | p -value after FDR |
| Delta | H to B | 0.77 | 0.64 | H to B | 0.76 | 0.64 |
| Theta | H to B | 0.43 | 0.74 | H to B | 2.17 | 0.10 |
| Alpha | H to B | 1.60 | 0.28 | H to B | 2.41 | 0.085 |
| Beta | B to H | -0.32 | 0.75 | H to B | 0.84 | 0.64 |
| Gamma | H to B | 0.62 | 0.67 | H to B | 3.00 | 0.030* |

**Supplementary Table 2. characteristics of the discovery and external cohorts**

| Characteristic | Discovery cohort | External cohort |
| --- | --- | --- |
| Sample size | 159 treatment cases | 30 |
| Clinical population | MDD | TRD |
| EEG condition | Oddball task | Eyes-closed rest |
| Recording duration | 6 min | 2-6 min |
| Sampling rate | 500 Hz | 1000 Hz |
| EEG channels | 26 | 22 |
| Amplifier | Neuroscan/ANT | Neurofax 1200 |
| rTMS protocol | Left HF/right LF/bilateral | Left iTBS |
| Outcome scale | BDI-II | HAMD converted to MADRS |

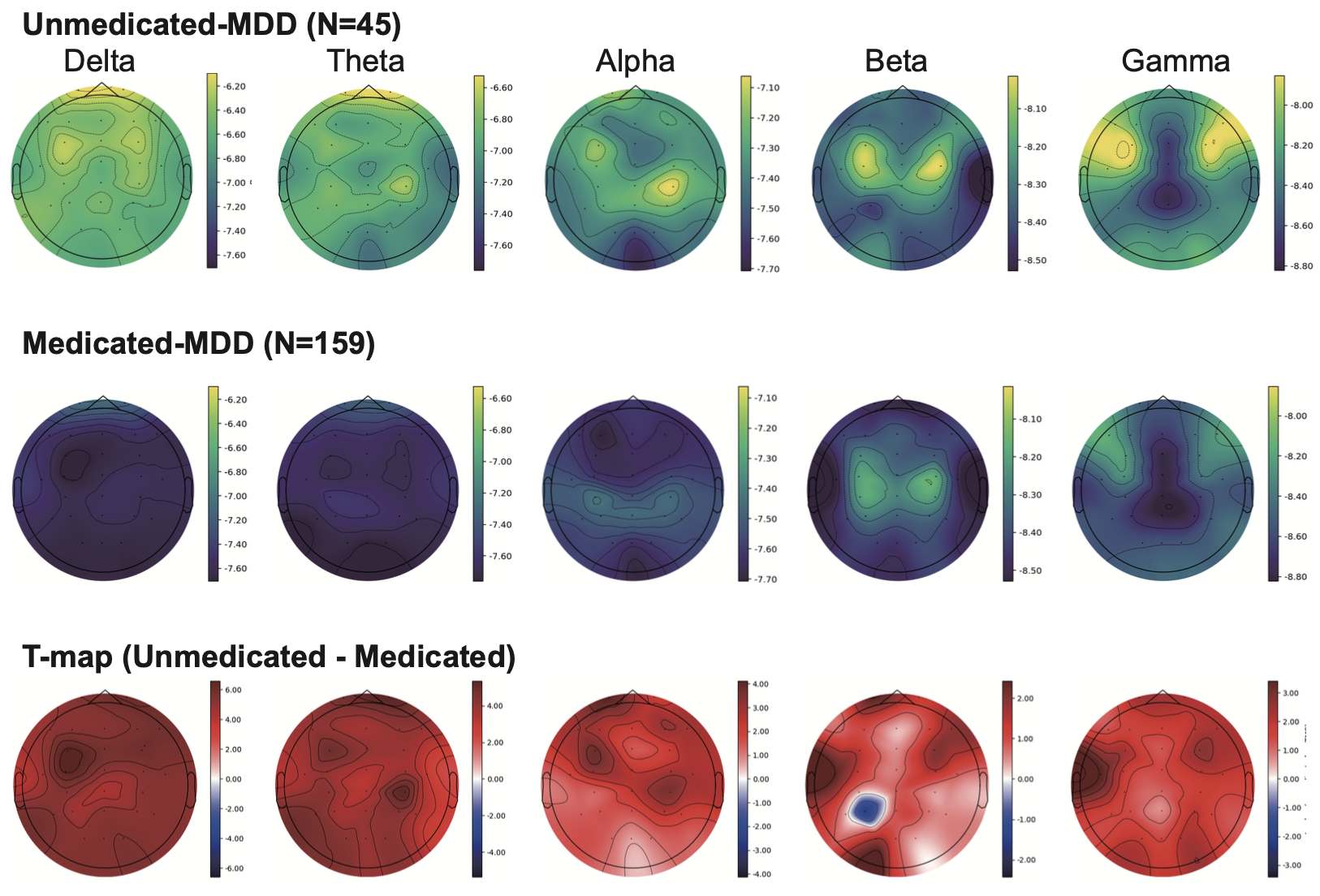

**Supplementary Figure 1**: The phase-amplitude coupling between IHR and EEG across subgroup of MDD

This figure visualizes the topography of PAC for each frequency band for unmedicated MDD group (top) and medicated MDD group (bottom), with lighter colors indicating stronger PAC.
